# Vascular and valvular calcification in high-risk Kenyan adults: correlates and an inverse HIV association driven by descending aortic calcium

**DOI:** 10.64898/2026.12.09.26369912

**Authors:** Mahima Chillakanti, Aditya Narashim, Srikanth Krishnan, Sidney Korir, Geoffrey Omondi, Bernard Gitura, John Kinuthia, Matthew Budoff, Chris T Longenecker, Alfred Osoti, Saate S Shakil

## Abstract

**Background:** Coronary artery calcium (CAC) is less common in high-cardiovascular-risk East Africans with and without HIV than in high-income settings. We investigated whether this pattern extends to aortic and valvular calcium and associated risk factors.

**Methods:** Early Structural Cardiovascular Disease, HIV, and Tuberculosis in East Africa (ASANTE) is a cross-sectional study evaluating coronary atherosclerosis in high-cardiovascular-risk Kenyans with chronically treated HIV (PWH) and HIV-negative controls (≥45 years; ≥1 cardiovascular risk factor). We quantified CAC, ascending and descending aortic calcium, and valvular (aortic and mitral) calcium on non-contrast ECG-gated CT using the Agatston method. We assessed Firth-penalized associations of risk factors and HIV with CAC, vessel composite (CAC or descending aortic), and valve composite (aortic or mitral) calcium.

**Results:** Among 140 PWH and 135 controls, mean age was 58 years, 51% were female, and risk factors were common (88% abdominally obese, 70% with hypertension, 34% with diabetes). CAC, descending aortic, aortic valve, and mitral valve calcium prevalence was 16%, 10%, 12%, and 2%. In multivariable models, diabetes and hypertension were associated with CAC, while age was associated with vessel and valve composite calcium. HIV was not associated with CAC, but was inversely associated with the vessel composite (OR 0.44 [95% CI 0.23-0.83]), driven by descending aortic calcium (0.28 [0.09-0.74]); this association was robust across multiple sensitivity analyses.

**Conclusions:** Despite high risk, vascular calcification was uncommon in this East African cohort, and HIV was inversely associated with descending aortic calcium. Whether this pattern extends to non-calcified plaque merits further study.

## Introduction

While subclinical atherosclerosis is common even in low- to moderate-risk cohorts in high-income countries (24% to 53%) [1–3], emerging data from East Africa suggest a paradoxical pattern of low atherosclerotic prevalence despite high cardiovascular risk. In recent studies, 79% of moderate- to high-risk urban Ugandans and 92% of low- to moderate-risk rural Ugandans were free of any coronary atherosclerosis by coronary CT angiography [4–6], despite 50% of participants in both studies having HIV, an independent atherosclerotic risk factor in high-income settings [7–10]. In another report from the urban Ugandan cohort, the odds of calcified coronary plaque were at least 86% lower than in a comparable US-based cohort, regardless of HIV status [11].

Whether these patterns in the region extend to extra-coronary calcification, including large vessel or valvular calcium, has not, to our knowledge, been systematically investigated. Coronary artery calcium (CAC), a measure of calcified plaque, shares risk factors with thoracic aortic [12] and aortic valve calcium [13], both of which are associated with adverse cardiovascular outcomes [14, 15]. However, coronary and extra-coronary calcium do not always overlap: in the Multi-ethnic Study of Atherosclerosis cohort, 41% of participants with significant aortic valve calcium ≥100 had limited CAC (CAC <100), including 14% with zero CAC [16]. It remains unclear to what extent various cardiovascular risk factors, including HIV, may contribute to the development of calcium in different vascular and valvular territories in this region. Characterizing these relationships may provide insight into whether established risk factors are associated with distinct subtypes of cardiovascular disease in this and other populations.

We previously reported descriptively on the low prevalence of CAC (18%) in this same cohort in a prior interim analysis (n = 105) [17]. In the present study, we increase the sample to evaluate vascular and valvular calcium across anatomic territories and identify prevalence, correlates, and relationships with HIV in this high-cardiovascular-risk Kenyan cohort. We hypothesized that correlates of calcification would vary by anatomic territory.

## Methods

### Study population

The study was approved by the Kenyatta National Hospital-University of Nairobi Ethical Review Committee, the University of Washington Institutional Review Board, and University of California Los Angeles Institutional Review Board. E**a**rly **S**tructural C**a**rdiovascular Disease, HIV, a**n**d **T**uberculosis in **E**ast Africa (ASANTE) is an ongoing cross-sectional multimodal cardiac imaging study whose methods and interim descriptive results (n = 105) we reported previously [17, 18]. In brief, ASANTE comprises chronically treated (>6 months on stable antiretroviral therapy) persons with HIV (PWH) and HIV-negative controls. From November 2023 through October 2026, we enrolled eligible individuals aged ≥45 years with ≥1 cardiovascular risk factor (hypertension, diabetes, dyslipidemia, smoking, overweight/obesity) receiving routine outpatient care at Kenyatta National Hospital clinics in Nairobi, Kenya (PWH from HIV Comprehensive Care Centre; controls from Internal Medicine clinics). PWH and controls were strata-matched by age (targeting approximately 2:2:1 across 45-54, 55-64, and ≥65 years) and biological sex (targeting 50% female in both groups). We excluded individuals with a prior history of cardiovascular disease or contraindications to contrast coronary CT angiography in the parent study (e.g., pregnancy, contrast allergy, severe renal impairment). The present analysis (n = 275, including the 105 in the prior interim analysis) comprises the non-contrast cardiac CT imaging outcomes described below.

### Non-contrast cardiac CT outcomes

Participants underwent non-contrast electrocardiogram-gated cardiac CT (128-slice Siemens SOMATOM Definition or go.Top, Erlangen, Germany) as previously described [18]. Scans were read by a central cardiac CT core laboratory whose readers were masked to participant clinical data and HIV status. Coronary artery, ascending aortic, descending aortic, aortic valve, and mitral valve calcium were quantified with the Agatston method using semiautomated software (IntelliSpace Portal, version 10.1.3; Philips Medical Systems Nederland B.V., Best, The Netherlands) [19].

We evaluated the following prespecified primary outcomes separately: presence of (1) coronary artery calcium (CAC >0); (2) vessel composite (presence of either CAC >0 or descending aortic calcium >0); and (3) valve composite (presence of either aortic valve calcium >0 or mitral valve calcium >0). CAC was grouped with the descending aorta due to the latter’s strong associations with coronary artery disease [20, 21] and associations with more atherosclerotic risk factors than the ascending aorta [22]. We evaluated additional individual or composite anatomic territories as secondary outcomes and sensitivity analyses.

### Statistical analysis

We summarized and compared descriptive data between PWH and HIV-negative controls using two-sample t-tests (means) or Mann-Whitney-Wilcoxon tests (medians), Fisher’s exact tests, and Chi squared tests for continuous, binary, and categorical variables, respectively. We report observed values for descriptive data.

Given the modest number of calcium outcomes in this cohort, we applied univariable and sequentially adjusted multivariable Firth penalized logistic regression to assess relationships between exposure variables of interest and each of the primary outcomes. Full multivariable models included age (categorical; 45-54 [ref], 55-64, ≥65 years), sex (binary; female vs male [ref]), diabetes (binary), hypertension (binary), dyslipidemia (binary; total cholesterol ≥200 or HDL cholesterol <40 mg/dL), smoking status (binary; current vs former or never [ref], consistent with existing cardiovascular risk calculators), abdominal obesity (binary; waist-to-hip ratio >0.85 for females, >0.90 for males), renal dysfunction (binary; eGFR <60 mL/min/1.73 m^2^ based on CKD-EPI 2021 equations), and HIV status (binary). Missing covariate values (≤2 participants per variable) were imputed using single imputation. We used variance inflation factors (VIF) to evaluate multicollinearity among covariates and E-values for HIV associations to assess for residual confounding in our primary analyses. In secondary analyses, we evaluated calcification in additional individual or composite anatomic territories using similar approaches.

To assess robustness of HIV associations across primary and secondary outcomes, we employed sequential sensitivity models adjusted for aggregate 10-year risk of total cardiovascular disease, estimated using the American Heart Association Predicting Risk of Cardiovascular Disease Events (PREVENT) Equations (base model) [23]. As a substantial portion of our cohort had input variables outside the PREVENT calculator’s range (and thus PREVENT risk could not be calculated), we generated a “clamped” dataset for our main sensitivity analyses using the imputed full-cohort data (n = 275). In this dataset, we fixed out-of-range input variable values to the closest upper or lower bound allowed by PREVENT, thus allowing calculation of PREVENT risk for these participants and their inclusion in downstream analyses. We adjusted for behavioral and socioeconomic variables in additional sensitivity analyses.

In exploratory analyses, we evaluated sex-specific and HIV-specific effects on the primary outcomes of interest. In interaction models in the full cohort, we assessed whether the association of HIV with the primary outcomes differed by sex.

All analyses were performed in RStudio with R version 4.5.1 (logistf package for Firth regression). We report odds ratios (OR) and 95% confidence intervals (CI); p <0.05 was considered statistically significant.

## Results

### Cohort characteristics and calcium prevalence

Over 1600 participants were screened, of whom 304 were enrolled and 275 had available clinical and imaging data, and were included in this analysis (**Figure 1**). **Table 1** summarizes demographic and clinical characteristics. Among all 275 participants, 51% were female. PWH (n = 140) were younger than controls (n = 135), with mean ages of 56.5 vs 58.9 years, respectively (p = 0.008). Eighty-eight percent of the cohort was abdominally obese, 70% had hypertension, 43% had dyslipidemia, and 34% had diabetes, while current smoking was uncommon (9%). Other characteristics were comparable, except statin therapy, which was more common in controls (12% vs 3%; p = 0.005), and HDL cholesterol, which was lower in PWH (43 vs 49 mg/dL, p = 0.003). Of the 20 participants on statin therapy, all had at least one of the following: diabetes (18), dyslipidemia (14), or hypertension (13). While aggregate mean 10-year cardiovascular risk was similar across PWH and controls (10.2% vs 11.7% by PREVENT; 11.0% vs 12.9% by Pooled Cohort Equations [PCE]), predictor values were out of range for 46 (17%) participants for the PREVENT calculator (most commonly total cholesterol <130 mg/dL and body mass index >39.9 kg/m^2^), and 20 participants (7%) for the PCE calculator.

**Figure 1.**
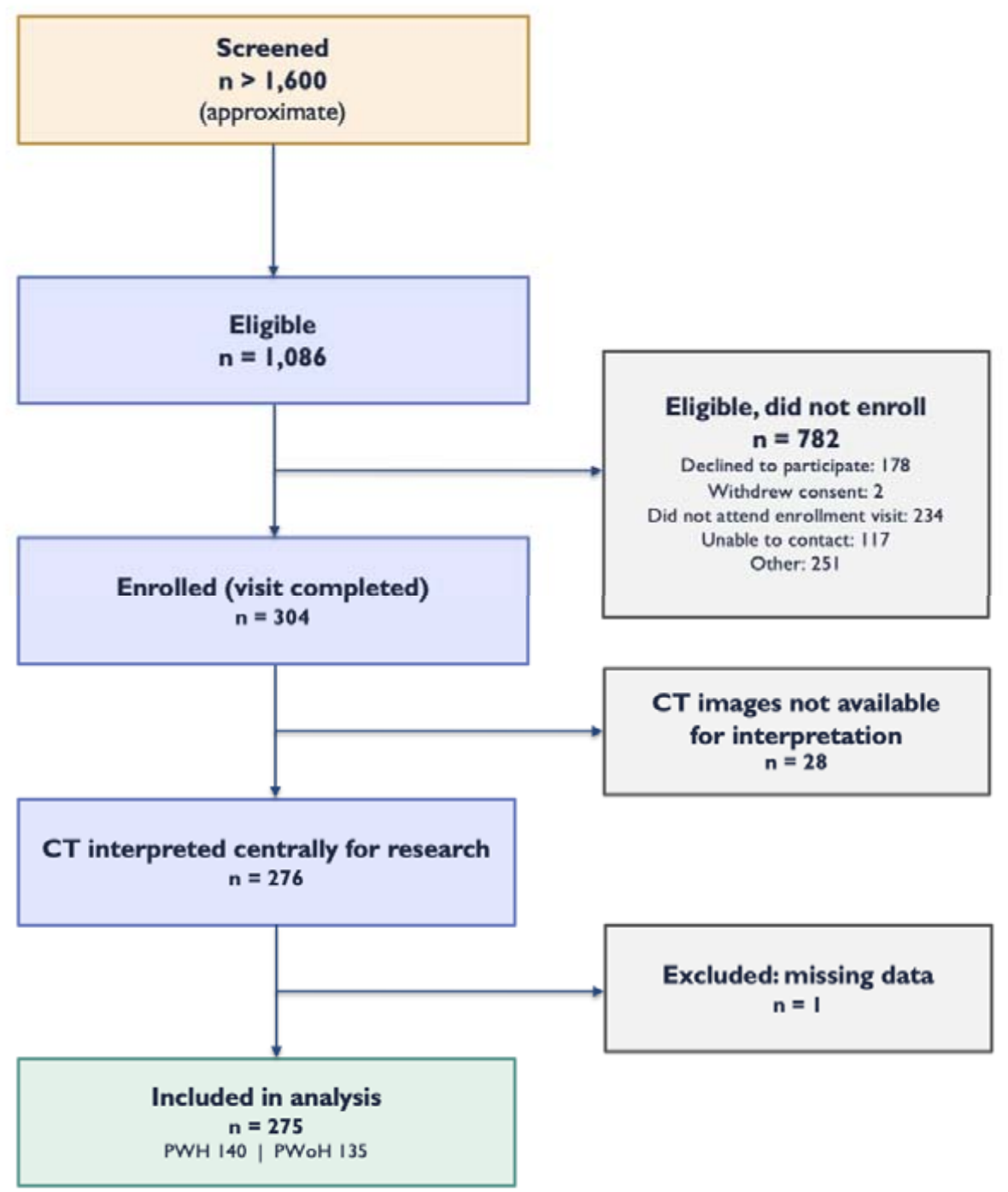
Participant flow. Screening and enrollment through 19 Oct 2026, the date the sample was frozen for this analysis, including persons with HIV (PWH) and persons without HIV (PWoH).

**Table 1.** Demographic and clinical characteristics. P-values are derived using two-sample t-tests (means) or Mann-Whitney-Wilcoxon tests (medians), Fisher’s exact tests, and Chi squared tests for continuous, binary, and categorical variables, respectively.

|  | **Overall<br>N = 275** | **PWH<br>N = 140** | **Control<br>N = 135** | **P<br>(PWH vs. Control)** |
|---|---|---|---|---|
| Age, years (mean ± SD) | 57.7 ± 7.5 | 56.5 ± 6.5 | 58.9 ± 8.3 | **0.008\*** |
| Female sex, n (%) | 141 (51) | 68 (49) | 73 (54) | 0.40 |
| Mean 10-year total CVD risk by PREVENT equations, % | 11.0% | 10.2% | 11.7% | 0.11 |
| Uncategorized | 50 (18) | 25 | 25 |  |
| Mean 10-year PCE ASCVD risk score, % | 11.9% | 11.0% | 12.9% | 0.20 |
| Uncategorized | 23 (8) | 8 (6) | 15 (11) |  |
| **Past medical history, n (%)** |  |  |  |  |
| Diabetes | 94 (34) | 41 (29) | 53 (39) | 0.10 |
| Hypertension | 192 (70) | 96 (69) | 96 (71) | 0.69 |
| On antihypertensive treatment | 171 (62) | 81 (58) | 90 (67) | 0.14 |
| Dyslipidemia | 118 (43) | 52 (37) | 66 (49) | 0.051 |
| On statin therapy | 20 (7) | 4 (3) | 16 (12) | **0.005\*** |
| Current smoker | 26 (9) | 14 (10) | 12 (9) | 0.84 |
| Time since HIV diagnosis, years (median [1st, 3rd quartile]) | -- | 17.6 [12.5, 20.6] | -- |  |
| Antiretroviral therapy duration, years | -- | 15.5 [10.5, 18.3] | -- |  |
| Dolutegravir-based regimen, n (%) | -- | 125 (89%) | -- |  |
| Tenofovir + 3TC/FTC backbone, n (%) | -- | 126 (90%) | -- |  |
| Body mass index, n (%) |  |  |  | 0.48 |
| Normal | 65 (24) | 38 (28) | 27 (20) |  |
| Overweight | 99 (36) | 50 (36) | 49 (37) |  |
| Obese | 105 (39) | 49 (36) | 56 (42) |  |
| Underweight | 3 (1) | 1 (1) | 2 (1) |  |
| Waist-to-hip ratio (mean ± SD) | 0.93 ± 0.06 | 0.93 ± 0.07 | 0.93 ± 0.06 | 0.69 |
| Abdominal obesity, n (%) | 239 (88) | 123 (88) | 116 (87) | 0.72 |
| Systolic blood pressure, mmHg (mean ± SD) | 140 ± 20 | 140 ± 20 | 141 ± 20 | 0.82 |
| Diastolic blood pressure, mmHg (mean ± SD) | 85 ± 11 | 86 ± 11 | 84 ± 12 | 0.08 |
| Total cholesterol, mg/dL (mean ± SD) | 189 ± 42 | 188 ± 36 | 189 ± 47 | 0.81 |
| Low-density lipoprotein cholesterol, mg/dL (mean ± SD) | 112 ± 37 | 112 ± 34 | 111 ± 41 | 0.84 |
| High-density lipoprotein cholesterol, mg/dL (mean ± SD) | 46 ± 15 | 43 ± 12 | 49 ± 17 | **0.003\*** |
| eGFR, mL/min/1.73 m2 (mean ± SD) | 76 ± 17 | 74 ± 16 | 77 ± 18 | 0.17 |

Table 1 uses observed (non-imputed) data (N = 275); for the following variables, available N is less than 275: total cholesterol (n = 273), LDL (n = 269), HDL (n = 274), diastolic blood pressure (n = 274), waist-to-hip ratio (n = 273), history of dyslipidemia (n = 274), BMI (n = 272). Antiretroviral therapy duration was calculated for 134 participants; 6 were excluded due to implausible start dates (predating regimen availability or HIV diagnosis). Tenofovir backbone indicates tenofovir disoproxil fumarate or tenofovir alafenamide combined with lamivudine or emtricitabine; 9 participants had no nucleoside backbone recorded. Abdominal obesity was defined by sex-specific waist-to-hip ratio cutoffs (>0.85 in women, >0.90 in men). LDL cholesterol was calculated and is not reportable when triglycerides exceed 400 mg/dL. PCE and PREVENT risk estimates are reported as “uncategorized” when one or more inputs are missing or fall outside the validity range of the equation (PCE: age 40–79 years, total cholesterol 130–320 mg/dL, HDL 20–100 mg/dL, systolic blood pressure 90–200 mmHg; PREVENT: age 30-79 years, systolic blood pressure 90-180 mmHg, total cholesterol 130-320 mg/dL, HDL cholesterol 20-100 mg/dL, BMI 18.5-39.9 kg/m<sup>2</sup>, eGFR 15-140 mL/min/1.73 m<sup>2</sup>).
Abbreviations: PWH, people with HIV; PCE, pooled cohort equations; CAC, coronary artery calcium; eGFR, estimated glomerular filtration rate; 3TC: lamivudine; FTC: emtricitabine

CAC was present in 16% of the cohort (12% of PWH vs 19% of controls, p = 0.13; mean Agatston score 2.9 vs 7.4, respectively, p = 0.06; **Supplementary Table S1**; **Figure 2A**). Only 3 participants, all of whom were controls, had CAC >100; 2 were aged ≥65 years, while 1 was aged 55-64 (**Figure 2B**). Thoracic aortic calcium (ascending or descending) was more prevalent in controls (18% vs 6%; p = 0.002), driven by descending aortic calcium (17% in controls vs 4% in PWH, p <0.001). Aortic valve calcium displayed a similar pattern (18% of controls vs 6% of PWH, p = 0.005), while ascending aortic and mitral valve calcium were uncommon. Vessel composite (CAC or descending aorta) and valve composite (aortic or mitral valve) calcium were present in 60 and 38 participants, respectively (**Supplementary Table S1**).

**Figure 2.**
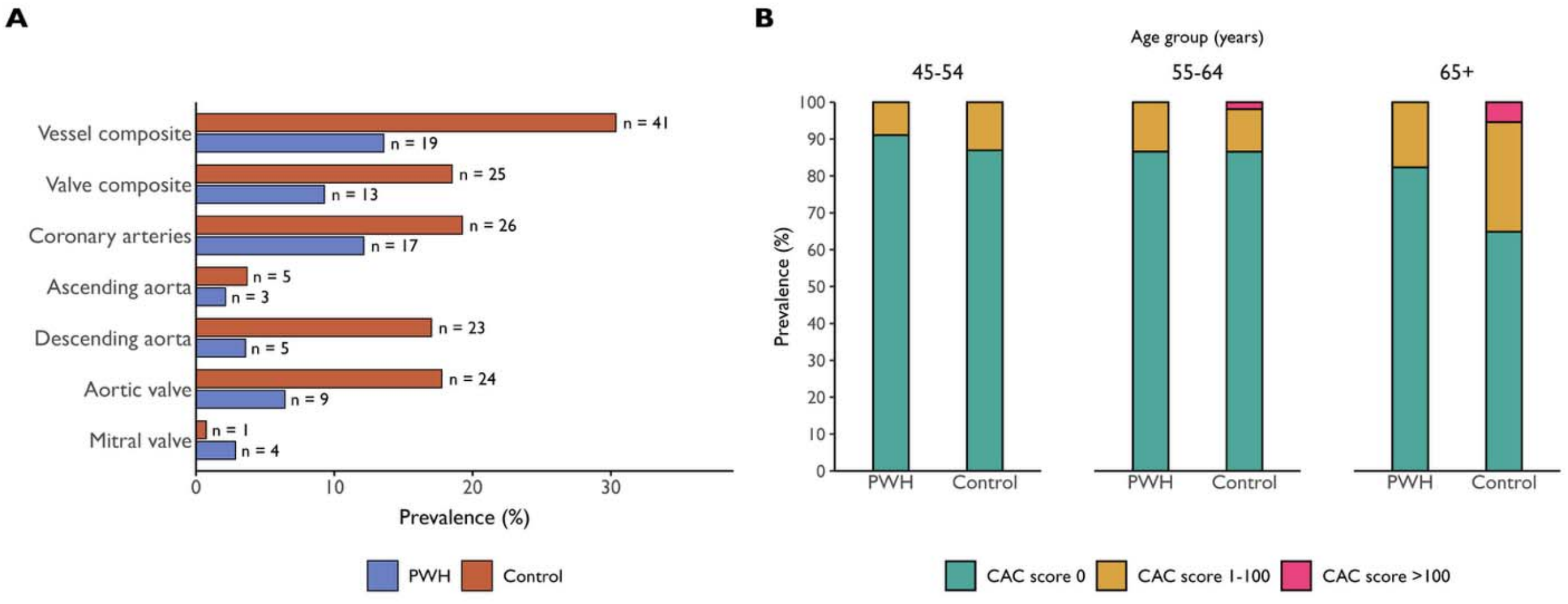
(A) Prevalence of vascular and valvular calcium stratified by HIV status (n = 275). (B) Prevalence and severity of coronary artery calcium (CAC) stratified by age group and HIV status (n = 275).

### Associations of risk factors and HIV with vascular and valvular calcium

In the full multivariable model for CAC, only diabetes (OR 2.45 [95% CI 1.16–5.21], p = 0.018) and hypertension (2.42 [1.01–6.35], p = 0.047) were associated with CAC, while HIV was not (0.69 [0.34-1.39]; **Table 2** and **Central Illustration**). Older age (≥65 years) was the only variable associated with higher odds of the vessel composite (4.03 [1.68-9.99], p = 0.002) and the valve composite (4.33 [1.63-12.2], p = 0.003). While HIV was not associated with the valve composite (0.61 [0.28-1.28]), it was inversely associated with aortic valve calcium alone (0.41 [0.17-0.94], p = 0.035; **Supplementary Table S2**). Variance inflation factors indicated that collinearity among the covariates in the multivariable risk factor model was minimal (all VIF values ≤1.5).

**Table 2.**
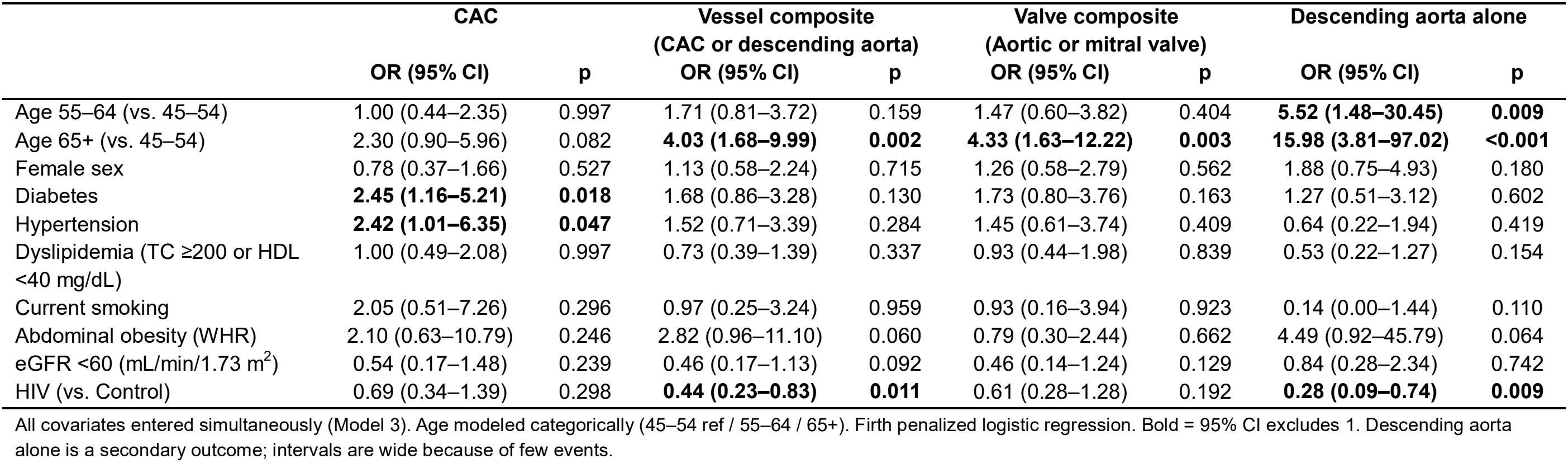
Fully adjusted multivariable model for vascular and valvular calcification.

|  | **CAC** |  | **Vessel composite<br>(CAC or descending aorta)** |  | **Valve composite<br>(Aortic or mitral valve)** |  | **Descending aorta alone** |  |
|  | **OR (95% CI)** | **p** | **OR (95% CI)** | **p** | **OR (95% CI)** | **p** | **OR (95% CI)** | **p** |
|---|---|---|---|---|---|---|---|---|
| Age 55–64 (vs. 45–54) | 1.00 (0.44–2.35) | 0.997 | 1.71 (0.81–3.72) | 0.159 | 1.47 (0.60–3.82) | 0.404 | **5.52 (1.48–30.45)** | **0.009** |
| Age 65+ (vs. 45–54) | 2.30 (0.90–5.96) | 0.082 | **4.03 (1.68–9.99)** | **0.002** | **4.33 (1.63–12.22)** | **0.003** | **15.98 (3.81–97.02)** | **<0.001** |
| Female sex | 0.78 (0.37–1.66) | 0.527 | 1.13 (0.58–2.24) | 0.715 | 1.26 (0.58–2.79) | 0.562 | 1.88 (0.75–4.93) | 0.180 |
| Diabetes | **2.45 (1.16–5.21)** | **0.018** | 1.68 (0.86–3.28) | 0.130 | 1.73 (0.80–3.76) | 0.163 | 1.27 (0.51–3.12) | 0.602 |
| Hypertension | **2.42 (1.01–6.35)** | **0.047** | 1.52 (0.71–3.39) | 0.284 | 1.45 (0.61–3.74) | 0.409 | 0.64 (0.22–1.94) | 0.419 |
| Dyslipidemia (TC ≥200 or HDL <40 mg/dL) | 1.00 (0.49–2.08) | 0.997 | 0.73 (0.39–1.39) | 0.337 | 0.93 (0.44–1.98) | 0.839 | 0.53 (0.22–1.27) | 0.154 |
| Current smoking | 2.05 (0.51–7.26) | 0.296 | 0.97 (0.25–3.24) | 0.959 | 0.93 (0.16–3.94) | 0.923 | 0.14 (0.00–1.44) | 0.110 |
| Abdominal obesity (WHR) | 2.10 (0.63–10.79) | 0.246 | 2.82 (0.96–11.10) | 0.060 | 0.79 (0.30–2.44) | 0.662 | 4.49 (0.92–45.79) | 0.064 |
| eGFR <60 (mL/min/1.73 m<sup>2</sup>) | 0.54 (0.17–1.48) | 0.239 | 0.46 (0.17–1.13) | 0.092 | 0.46 (0.14–1.24) | 0.129 | 0.84 (0.28–2.34) | 0.742 |
| HIV (vs. Control) | 0.69 (0.34–1.39) | 0.298 | **0.44 (0.23–0.83)** | **0.011** | 0.61 (0.28–1.28) | 0.192 | **0.28 (0.09–0.74)** | **0.009** |

All covariates entered simultaneously (Model 3). Age modeled categorically (45–54 ref / 55–64 / 65+). Firth penalized logistic regression. Bold = 95% CI excludes 1. Descending aorta alone is a secondary outcome; intervals are wide because of few events.

HIV was inversely associated with the vessel composite (OR 0.44, 95% CI 0.23-0.83, p = 0.011) in the full multivariable risk factor model, driven by descending aortic calcium (0.28 [0.09-0.74], p = 0.009; **Table 2**); this association attenuated but held when the ascending aorta was included in the composite (0.51 [0.27-0.94], p = 0.032; **Supplementary Table S2**). The association also persisted in sensitivity analyses adjusting for the PREVENT score in place of individual risk factors for the vessel composite (0.42 [0.22-0.78], p = 0.006; **Table 3**) and descending aorta (0.25 [0.09-0.65], p = 0.004; **Supplementary Table S2**). HIV’s association with the vessel composite remained robust to additional PREVENT sensitivity analyses, regardless of whether PREVENT was included in the model as a continuous variable or risk quartiles, and whether age and sex (which are already included within PREVENT’s calculator) were excluded from the model (**Supplementary Table S3**). Addition of sleep and physical activity to the PREVENT model did not attenuate the inverse association between HIV and the vessel composite (0.39 [0.20-0.73]), nor did addition of educational attainment (0.41 [0.22-0.76]; **Supplementary Table S4**). For the HIV association in the full multivariable risk factor model, E-values indicated that an unmeasured confounder would need to be associated with both HIV and the vessel composite by a risk ratio of at least 2.37 each, beyond the measured covariates, to fully explain the association (risk ratio 1.42 to shift the CI to include the null).

**Table 3.** HIV association across sequential models.

| **Model** | **OR (95% CI)** | **p** | **n** |
|---|---|---|---|
| **CAC** |  |  |  |
| Model 1 (Unadjusted) | 0.59 (0.30–1.12) | 0.106 | 275 |
| Model 2 (+Age, Sex) | 0.65 (0.32–1.28) | 0.210 | 275 |
| Model 3 (+Risk factors) | 0.69 (0.34–1.39) | 0.298 | 275 |
| Model 4 (+PREVENT, clamped) | 0.68 (0.34–1.35) | 0.271 | 275 |
| **Vessel composite (CAC or descending aortic calcium)** |  |  |  |
| Model 1 (Unadjusted) | **0.37 (0.20–0.66)** | **<0.001** | 275 |
| Model 2 (+Age, Sex) | **0.41 (0.22–0.76)** | **0.004** | 275 |
| Model 3 (+Risk factors) | **0.44 (0.23–0.83)** | **0.011** | 275 |
| Model 4 (+PREVENT, clamped) | **0.42 (0.22–0.78)** | **0.006** | 275 |
| **Valve composite (aortic or mitral valve)** |  |  |  |
| Model 1 (Unadjusted) | **0.46 (0.22–0.92)** | **0.027** | 275 |
| Model 2 (+Age, Sex) | 0.56 (0.27–1.16) | 0.122 | 275 |
| Model 3 (+Risk factors) | 0.61 (0.28–1.28) | 0.192 | 275 |
| Model 4 (+PREVENT, clamped) | 0.59 (0.27–1.22) | 0.154 | 275 |

Models: 1 unadjusted; 2 age, sex; 3 + diabetes, hypertension, dyslipidemia, smoking, WHR, eGFR. Model 4 substitutes clamped continuous PREVENT for the individual risk-factor set (does not add to it). Firth penalized logistic regression. Bold = 95% CI excludes 1.

In exploratory stratified analyses restricted to PWH (n = 140), longer HIV duration was not associated with CAC (OR per year 0.98 [95% CI 0.91-1.06]) or the vessel composite (1.00 [0.93-1.07]) in models adjusted for PREVENT-estimated cardiovascular risk. While CAC was more common in men than women (20% vs 11%, p = 0.048), there were no differences in sex-stratified associations of HIV with CAC, the vessel composite, or valve composite (p for HIV × sex interaction >0.6 for all; **Supplementary Table S4**).

## Discussion

To our knowledge, this is the first study to systematically characterize the distribution of extra-coronary vascular and valvular calcification in an East African population of persons with and without HIV. Our findings support the growing literature that atherosclerotic vascular changes are generally less common in East Africans than in comparator cohorts from high-income settings, regardless of HIV status, and point toward potential differences in associated risk factors across anatomic vascular beds. We also identified an unexpected but robust inverse association of HIV with composite vessel calcium, driven by descending aortic calcium, that does not appear in the available literature.

HIV’s inverse association with the vessel composite, driven by descending aortic calcium, did not appear dependent on phenotype definition (modestly attenuated with inclusion of ascending aorta in the vessel composite) or model specification (individual risk factors vs aggregate PREVENT risk), nor explained by behavioral (sleep, physical activity) or socioeconomic (educational attainment) factors. Statin use, which can affect calcification, was rare overall (20 of 275) but significantly more common in controls; however, all statin users had one or more risk factors that were captured as covariates in our primary models. To our knowledge, only two existing studies have described extra-coronary calcification in PWH, and our findings contrast with both. In the US-based Multicenter AIDS Cohort Study of males with and without HIV, HIV was not associated with thoracic aortic calcium, though this study did not evaluate the ascending and descending aorta separately [24]. In this same study, HIV was positively associated with aortic valve calcium; although aortic valve calcium was a secondary outcome in our study, we observed an inverse association with HIV. In a retrospective South African cohort, prevalence of aortic valve calcium did not differ by HIV status, though this study was limited by its use of non-gated chest CT, and absolute prevalence of valve calcification was very low (≤2%) given the young age of the cohort (≤45 years) [25]. Although HIV’s association with calcium in other anatomic territories was non-significant, the direction of the estimates (OR <1) was consistent across all primary outcomes, suggesting a global lower-calcium pattern that our sample size and small number of events could not fully detect. Our vascular findings, if validated, may reflect different plaque composition in PWH, wherein non-calcified plaque predominates, as has been demonstrated in the coronary bed [26, 27]. The association of HIV with thoracic aortic calcium should be further evaluated in multi-country studies to determine whether our observation is cohort- or region-specific.

Among traditional risk factors, older age was significantly associated with calcium across all territories except CAC, where the signal was directionally consistent but nonsignificant; this is in line with established literature identifying older age as a primary risk factor for coronary, aortic, and valvular calcium [13, 28]. By contrast, diabetes and hypertension, two of the strongest risk factors for atherosclerosis, were significantly associated only with CAC. Their associations attenuated to include the null in the vessel composite, driven by inclusion of descending aortic calcium in the outcome; in the descending aorta-only models, estimates for diabetes and hypertension associations were not only non-significant, but inverted. While we were likely underpowered to detect associations of other cardiometabolic covariates, our findings suggest risk factors for calcification may vary across anatomic territories. This fits a broader framework in which cardiovascular calcification is increasingly understood as a heterogeneous group of disease processes as opposed to a single phenotype, with local differences in embryologic origin, cellular and extracellular composition, hemodynamics, and inflammation shaping how individual structures respond to the same systemic risk factors [29, 30]. Our findings emphasize the importance of characterizing individual calcification phenotypes in diverse populations including sub-Saharan Africa.

Despite our unique setting, cardiovascular risk-enriched design, and cardiac imaging outcomes, our observations should be appraised in the context of several limitations. These include the cross-sectional design, limited sample size, and relatively small number of events, the last of which limited power but itself remains an important paradoxical finding in this high-risk cohort. Further, whether our vascular calcium findings extend to non-calcified plaque, which cannot be detected by non-contrast cardiac CT, remains to be seen and can be investigated using coronary CT angiography data acquired in the parent ASANTE study [18].

## Conclusions

In a high-cardiovascular-risk Kenyan cohort, we identified an inverse association of HIV with vessel composite calcium, driven by the descending aorta, that persisted through multiple sensitivity analyses and additional confounder adjustment. Our hypothesis-generating findings suggest that calcification-associated risk factors may vary across anatomic territories, underscoring the need for comparative studies evaluating multi-territory cardiovascular calcification in this region and beyond.

## Data Availability

The data supporting the findings of this study are not publicly available due to applicable data protection and data-governance requirements.

## Acknowledgments

We thank the ASANTE study participants for generously sharing their time to make this research possible.

## Declaration of AI use in the manuscript preparation process

Claude Sonnet 5.5 (Anthropic) was used to refine and debug code for data cleaning and analysis, formatting, and copy-editing of manuscript drafts. The authors planned all analyses, executed all code, verified the output, drafted and reviewed all content, and take full responsibility for the manuscript.

## Funding

This work was supported by the Firland Foundation [20220003] (SSS), American Heart Association [24SCEFIA1258761] (SSS), and the UCLA AIDS Institute. The funders had no role in study design or execution.

**CRediT authorship contribution Statement: Mahima Chillakanti**: Methodology, Writing – original draft, Writing – review and editing, Data curation. **Aditya Narashim**: Investigation, Writing – review and editing. **Srikanth Krishnan**: Investigation, Methodology, Writing – review and editing. **Sidney Korir**: Project administration, Investigation, Writing – review and editing.

**Geoffrey Omondi**: Project administration, Writing – review and editing. **Bernard Gitura**: Supervision, Project administration, Resources, Writing – review and editing. **John Kinuthia**: Supervision, Writing – review and editing. **Matthew Budoff**: Investigation, Resources, Supervision, Writing – review and editing. **Chris T Longenecker**: Conceptualization, Methodology, Writing – review and editing. **Alfred Osoti**: Supervision, Project administration, Writing – review and editing. **Saate S Shakil**: Conceptualization, Data curation, Formal analysis, Funding acquisition, Methodology, Project administration, Supervision, Resources, Writing – original draft, Writing – review and editing

**Ethical review statement:** The study was approved by the Kenyatta National Hospital-University of Nairobi Ethical Review Committee, the University of Washington Institutional Review Board, and University of California Los Angeles Institutional Review Board.

---

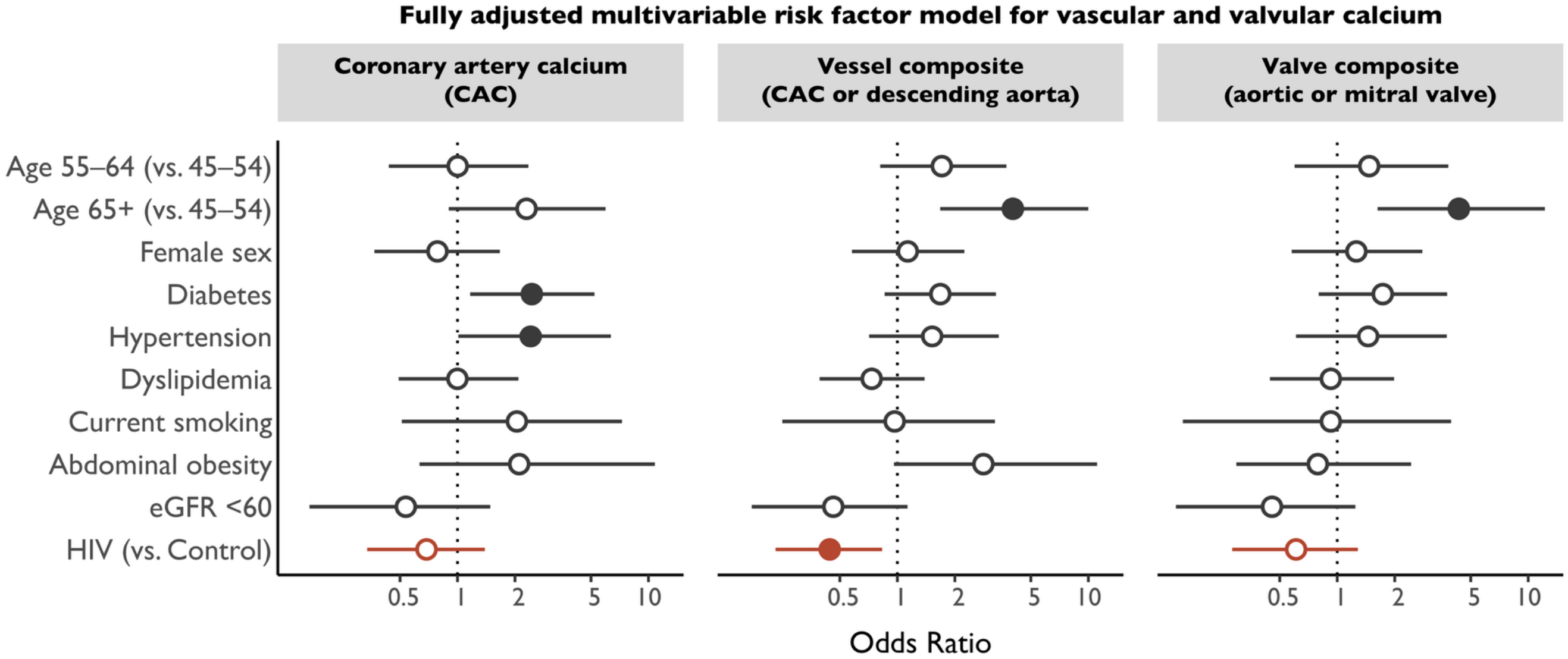
Central Illustration. Multivariable-adjusted associations of risk factors with coronary artery calcium (CAC), vessel composite (CAC or descending aorta), and valve composite (aortic or mitral valve) calcium. Horizontal bars represent 95% confidence intervals; shaded circles indicate statistically significant associations (p < 0.05).

