## Supplementary Tables for "Vascular and valvular calcification in high-risk Kenyan adults: correlates and an inverse HIV association driven by descending aortic calcium"

**ASANTE Vascular/Valvular Calcium — Supplementary Tables**

| **Supplementary Table S1. Prevalence of vascular and valvular calcium stratified by HIV status.** | | | | |
| --- | --- | --- | --- | --- |
|  | **Overall**  **N = 275** | **PWH**  **N = 140** | **Control**  **N = 135** | **P**  **(PWH vs. Control)** |
| **Coronary artery calcium (CAC) >0, n (%)** | **43 (16)** | **17 (12)** | **26 (19)** | **0.13** |
| CAC Agatston score (mean ± SD) | 5.1 ± 19.9 | 2.9 ±13.2 | 7.4 ± 24.8 | 0.06 |
| **Thoracic aortic calcium >0, n (%)** | **32 (12)** | **8 (6)** | **24 (18)** | **0.002*** |
| Total thoracic aortic calcium Agatston score (mean ± SD) | 27.8 ± 206.9 | 6.5 ± 38.4 | 49.8 ± 291.6 | 0.09 |
| Ascending aorta calcium >0, n (%) | 8 (3) | 3 (2) | 5 (4) | 0.49 |
| Descending aorta calcium >0, n (%) | 28 (10) | 5 (4) | 23 (17) | <0.001* |
| **Aortic valve calcium >0, n (%)** | **33 (12)** | **9 (6)** | **24 (18)** | **0.005*** |
| Aortic valve calcium Agatston score (mean ± SD) | 10.2 ± 47.0 | 4.1 ± 23.0 | 16.4 ± 62.4 | 0.03* |
| **Mitral valve calcium >0, n (%)** | **5 (2)** | **4 (3)** | **1 (1)** | **0.37** |
| Mitral valve calcium Agatston score (mean ± SD) | 0.38 ± 5.38 | 0.12 ± 1.14 | 0.65 ± 7.60 | 0.42 |
| **Vessel composite (CAC or descending aorta) >0, n (%)** | **60 (22)** | **19 (14)** | **41 (30)** | **<0.001*** |
| Valve composite (aortic or mitral valve) >0, n (%) | 38 (14) | 13 (9) | 25 (19) | 0.035* |
| N = 275 (PWH n = 140; Control n = 135). * p < 0.05. | | | | |

| **Supplementary Table S2. Secondary calcium outcomes and alternative vessel composite definition (HIV association)** | | | |
| --- | --- | --- | --- |
| **Model** | **OR (95% CI)** | **p** | **n** |
| **Ascending aorta** | | | |
| Model 1 (Unadjusted) | 0.60 (0.14–2.31) | 0.462 | 275 |
| Model 2 (+Age, Sex) | 1.05 (0.22–4.72) | 0.946 | 275 |
| Model 3 (+Risk factors) | 1.33 (0.25–7.13) | 0.732 | 275 |
| Model 4 (+PREVENT, clamped) | 1.11 (0.23–5.06) | 0.887 | 275 |
| **Descending aorta alone** | | | |
| Model 1 (Unadjusted) | **0.19 (0.07–0.48)** | **<0.001** | 275 |
| Model 2 (+Age, Sex) | **0.25 (0.08–0.65)** | **0.003** | 275 |
| Model 3 (+Risk factors) | **0.28 (0.09–0.74)** | **0.009** | 275 |
| Model 4 (+PREVENT, clamped) | **0.25 (0.09–0.65)** | **0.004** | 275 |
| **Thoracic aortic (ascending or descending)** | | | |
| Model 1 (Unadjusted) | **0.29 (0.12–0.64)** | **0.002** | 275 |
| Model 2 (+Age, Sex) | **0.40 (0.16–0.92)** | **0.031** | 275 |
| Model 3 (+Risk factors) | 0.46 (0.18–1.08) | 0.074 | 275 |
| Model 4 (+PREVENT, clamped) | **0.40 (0.16–0.93)** | **0.033** | 275 |
| **Aortic valve alone** | | | |
| Model 1 (Unadjusted) | **0.33 (0.14–0.70)** | **0.004** | 275 |
| Model 2 (+Age, Sex) | **0.40 (0.17–0.89)** | **0.024** | 275 |
| Model 3 (+Risk factors) | **0.41 (0.17–0.94)** | **0.035** | 275 |
| Model 4 (+PREVENT, clamped) | **0.42 (0.18–0.94)** | **0.034** | 275 |
| **Vessel composite incl. ascending aorta (coronary, descending aorta, or ascending aorta)** | | | |
| Model 1 (Unadjusted) | **0.41 (0.22–0.73)** | **0.002** | 275 |
| Model 2 (+Age, Sex) | **0.47 (0.25–0.85)** | **0.012** | 275 |
| Model 3 (+Risk factors) | **0.51 (0.27–0.94)** | **0.032** | 275 |
| Model 4 (+PREVENT, clamped) | **0.47 (0.25–0.86)** | **0.015** | 275 |
| N = 275 (PWH n = 140; Control n = 135). Firth penalized logistic regression. Bold = 95% CI excludes 1. Final block: vessel composite additionally including the ascending aorta (robustness check for the primary CAC+DSC composite in Table 3). Mitral valve calcium (n = 5) not modeled because of inadequate events; reported descriptively in Supplementary Table S1. | | | |

| **Supplementary Table S3. PREVENT handling sensitivity (vessel composite, HIV association)** | | | |
| --- | --- | --- | --- |
| **Model** | **OR (95% CI)** | **p** | **n** |
| **Vessel composite (CAC or descending aorta)** | | | |
| Primary: Clamped PREVENT | **0.42 (0.22–0.78)** | **0.006** | 275 |
| S3a: Categorical PREVENT | **0.40 (0.21–0.74)** | **0.003** | 275 |
| S3b: Complete-case PREVENT | **0.49 (0.25–0.92)** | **0.027** | 229 |
| S3c: PREVENT only (no separate age or sex) | **0.41 (0.22–0.75)** | **0.004** | 275 |
| Primary: clamped continuous PREVENT. S3a: categorical PREVENT (observed-range quartiles + uncategorized). S3b: complete-case on observed-range PREVENT (excludes 46 with PREVENT not calculable). S3c: clamped PREVENT without separate age and sex terms (PREVENT already includes age and sex). Firth penalized logistic regression. Bold = 95% CI excludes 1. | | | |

| **Supplementary Table S4. HIV association adjusted for sleep and physical activity, and stratified by sex** | | | | | |
| --- | --- | --- | --- | --- | --- |
| **Outcome** | **Model 4** | **Model 4 + sleep + physical activity** | **Men only** | **Women only** | **P for HIV × sex** |
| CAC | 0.66 (0.32–1.32) | 0.63 (0.30–1.27) | 0.56 (0.23–1.29) | 1.05 (0.32–3.44) | 0.61 |
| Vessel composite | **0.40 (0.21–0.75)** | **0.39 (0.20–0.73)** | 0.45 (0.20–1.00) | 0.42 (0.15–1.09) | 0.78 |
| Valve composite | 0.61 (0.28–1.27) | 0.63 (0.29–1.34) | 0.51 (0.18–1.35) | 0.72 (0.23–2.16) | 0.73 |
| Vessel composite includes CAC or descending aortic calcium; valve composite includes aortic valve or mitral valve calcium.  HIV odds ratios (95% CI). Model 4: HIV + age category + sex + clamped PREVENT. Columns 2–3 are fit on the same 271 participants with complete sleep and physical activity data (PWH n = 138; Control n = 133). Self-reported sleep and physical activity were entered as binary AHA Life's Essential 8 indicators (7 to <9 h per night; ≥150 min/week of moderate-to-vigorous activity including walking); covariate estimates are not shown. Men only and women only: adjusted for age category (men n = 134; women n = 141). P for HIV × sex: interaction on the model with age category and sex. Firth penalized logistic regression. Bold = 95% CI excludes 1.  Additional adjustment for education (primary or less, secondary or high school, college or higher) in all participants (N = 275) did not change the HIV estimates (vessel composite OR 0.42 → 0.41). In women (N = 141), additional adjustment for menopausal status did not change the HIV estimates (vessel composite OR 0.43 → 0.42). | | | | | |
